# Biometrics-Guided Magnetic EEG Resonance Therapy for Posttraumatic Stress Disorder

**DOI:** 10.64898/2026.12.22.26371160

**Authors:** Adele M K Gilpin, Bruce Thompson, Israel Liberzon, Spencer O Miller, Enxu Zhao, M Penny Levin, Rebecca M Allen, Oluseyi Awodele, Robert G Bota, James Chung, Michael Hollifield, Phillip Kim, Se-Young Lee, Walter J Mysiw, Sandeep Vaishnavi, David Keyser, Patrick J Silva, Kenneth S Ramos

## Abstract

**Importance:** Posttraumatic stress disorder (PTSD) is associated with substantial morbidity, disability, and health care burden. Available treatments leave many patients symptomatic, supporting development of effective nonpharmacologic options.

**Objective:** To evaluate the effectiveness and safety of personalized, electroencephalography-guided transcranial magnetic stimulation (TMS) for adults with chronic PTSD.

Design, Setting, and Participants: Prospective, parallel-group, double-blind, randomized, sham-controlled clinical trial conducted at 8 US research sites from March 2022 through October 2025. Adults 18 to 65 years with DSM-5 PTSD of 6 or more months’ duration and PTSD Checklist for DSM-5 (PCL-5) score of 30 or greater were eligible. A total of 158 participants were randomized; mean (SD) age was 40.1 (9.6) years.

**Interventions:** Participants were randomized 1:1 to Active or Sham treatment. Active treatment used a personalized stimulation pulse rate of 8 to 13 Hz derived from resting-state EEG and ECG; stimulation was delivered at 80% of motor threshold in up to 25 sessions over 6 weeks. The Sham condition incorporated matched procedural and auditory features designed to preserve blinding.

**Main Outcomes and Measures:** The primary outcome was Screening-to-F2 change in PCL-5 total score. CAPS-5 total score was a secondary outcome. Efficacy analyses used baseline-adjusted linear regression with multiple imputation in the intention-to-treat population. Safety and participant blinding also were evaluated.

**Results:** Seventy-seven participants were assigned to Active and 81 to Sham treatment. Active treatment produced greater improvement than Sham on the PCL-5 (adjusted between-group difference, −4.62 points; 95% CI, −9.14 to −0.10; *P* =.0449) and CAPS-5 (−7.42 points; 95% CI, −11.65 to −3.19; *P* =.0006). CAPS-5 remission occurred in 68.2% of Active participants and 45.6% of Sham participants (*P* =.008). Active group PCL-5 scores continued declining after F2. Adverse-event rates were similar between groups; no serious adverse events occurred. Formal blinding analyses supported preservation of participant blinding.

**Conclusions and Relevance:** Personalized biometrics-guided TMS significantly reduced participant-reported and clinician-administered PTSD symptom severity compared with Sham and had a favorable safety profile. These findings support personalized biometrics-guided TMS as a safe and effective nonpharmacologic treatment option for adults with chronic PTSD.

**Trial Registration:** ClinicalTrials.gov Identifier: NCT02990793; Registered 10 Nov 2016; https://clinicaltrials.gov/study/NCT02990793?intr=Mert&viewType=Card&rank=1#study-overview

## Introduction

Posttraumatic stress disorder (PTSD) is associated with substantial psychological distress, functional impairment, medical morbidity, and health care use. Approximately 3.6% of US adults experience PTSD in a given year, with higher prevalence among women and populations exposed to violence and disasters. The estimated annual societal cost of PTSD in the United States exceeds $230 billion.^1,2^

Evidence-based trauma-focused psychotherapies are first-line treatments, but completion, acceptability, availability, and response vary. Sertraline and paroxetine are the only FDA-approved medications for PTSD; pivotal trials showed modest incremental benefit despite substantial placebo-group improvement.^3–6^ These limitations support continued development of effective, well-tolerated, nonpharmacologic interventions.

Repetitive transcranial magnetic stimulation (rTMS) is a noninvasive neuromodulation method for altering cortical excitability and neuronal network activity. Sham-controlled studies and evidence syntheses have reported potentially beneficial effects of rTMS on PTSD symptoms across varied stimulation parameters and study populations.^7–11^ Conventional rTMS protocols generally prescribe fixed stimulation pulse rates, although endogenous oscillatory characteristics vary among individuals. Individual endogenous alpha rate is a measurable neurophysiological characteristic, and research indicates that rhythmic stimulation can interact with or entrain endogenous oscillatory activity.^12–14^

Magnetic EEG Resonance Therapy (MeRT) is a personalized biometrics-guided rTMS regimen in which the stimulation pulse rate is selected based on endogenous oscillatory characteristics identified by a multivariate algorithm applied to resting-state EEG/ECG data. Rhythmic TMS can interact with intrinsic neural oscillations in a pulse rate-dependent manner, and experimental and theoretical studies suggest that stimulation delivered near an individual’s intrinsic oscillatory frequency may enhance neural entrainment and modulate endogenous oscillatory activity.^15–17^ By aligning stimulation with each individual’s derived alpha pulse rate rather than applying a single fixed pulse rate across the treatment population, the MeRT approach is intended to engage these pulse rate-dependent neuromodulatory mechanisms. Whether such engagement contributes to changes in neural function and PTSD symptom severity remains a mechanistic hypothesis. The effectiveness of this personalized approach had not previously been established in a multicenter, double-blind, sham-controlled randomized clinical trial. The treatment protocol targeted the frontal midline (Fz) location of the International 10/20 system, corresponding approximately to the dorsomedial prefrontal cortex. The dorsomedial prefrontal cortex was selected because prefrontal circuitry is implicated in PTSD and is accessible to TMS. The protocol therefore used a standardized anatomical treatment location while individualizing the stimulation pulse rate rather than the stimulation site.

The MeRT-005-B randomized clinical trial evaluated the effectiveness and safety of personalized biometrics-guided MeRT in adults with chronic PTSD. The prespecified primary outcome was change from Screening to the end of blinded treatment in participant-reported PTSD symptom severity measured by the PCL-5. Additional outcomes were examined using methods that preserved the study statistical alpha level using alpha propagation and tests for multiple endpoints, including the CAPS-5.

## Methods

### Study Design and Oversight

MeRT-005-B was a prospective, parallel-group, double-blind, randomized, sham-controlled, multicenter clinical trial conducted at 8 US research sites from March 2022 through October 2025. Participants with chronic PTSD were randomized 1:1 to Active or Sham treatment. The blinded treatment phase consisted of up to 25 sessions over no more than 6 weeks. An abbreviated assessment (F1) consisting of the PCL-5 and blinding effectiveness was conducted between sessions 11 and 14. The primary assessment (F2) including all outcomes was conducted after the last treatment; the assessment window opened on Day 33 (where Day 1 was the day of the first treatment) and closed on Day 49. The study was conducted under US Food and Drug Administration Investigational Device Exemption G160145; a central institutional review board approved the protocol and informed-consent materials, all participants provided written informed consent, and an independent Data and Safety Monitoring Board monitored study conduct and safety. The trial was registered at ClinicalTrials.gov (NCT02990793).

Additional details regarding recruitment, COVID-era study conduct, centralized psychiatric assessment procedures, and data-collection transitions are provided in Supplement 1 in the eMethods section. Patients and members of the public were not involved in the design, conduct, or reporting of this trial. The report of the trial follows the CONSORT 2025 reporting guideline.

### Participants and Concomitant Treatment

Eligible participants were adults aged 18 to 65 years with PTSD according to DSM-5 criteria, confirmed by the Clinician-Administered PTSD Scale for DSM-5 (CAPS-5),^18^ with symptoms present for at least 6 months and a Screening PTSD Checklist for DSM-5 (PCL-5)^19^ total score of 30 or greater. Principal exclusions included index trauma before age 16 years; previous electroconvulsive therapy, rTMS, or MeRT; clinically significant neurologic disease or EEG findings associated with seizure risk; contraindications to magnetic stimulation; clinically significant or uncontrolled medical illness; pregnancy; major depressive disorder, bipolar disorder, schizophrenia, or other psychiatric conditions that could compromise safety or interpretation; and elevated risk of suicide or violence. Complete eligibility criteria are provided in the Box.

Antipsychotic medications, benzodiazepines, and anticonvulsants were prohibited within 30 days before Screening. NDRI, SSRI, SNRI, and quasi-benzodiazepine regimens were permissible but required to be stable for at least 60 days before Screening and to remain unchanged through F2. Ongoing psychotherapy was permissible when initiated at least 60 days before Screening and expected to remain unchanged during the blinded phase. Additional concomitant-treatment details are provided in the eMethods and eTable 1 in Supplement 1.

**Table 1.** Baseline Demographic and Clinical Characteristics and Concomitant Treatments.

| **Characteristic** | **Active MeRT<br>(N = 77)** | **Sham MeRT<br>(N = 81)** | **Overall<br>(N = 158)** |
|---|---|---|---|
| Age, mean (SD), y | 40.5 (9.99) | 39.8 (9.25) | 40.1 (9.59) |
| **Sex, No. (%)** |  |  |  |
| Female | 61 (79.2) | 60 (74.1) | 121 (76.6) |
| Male | 16 (20.8) | 21 (25.9) | 37 (23.4) |
| **Race, No. (%)** |  |  |  |
| American Indian or Alaska Native | 1 (1.3) | 1 (1.2) | 2 (1.3) |
| Asian | 2 (2.6) | 5 (6.2) | 7 (4.4) |
| Black or African American | 19 (24.7) | 14 (17.3) | 33 (20.9) |
| Native Hawaiian or Other Pacific Islander | 0 | 1 (1.2) | 1 (0.6) |
| White | 49 (63.6) | 51 (63.0) | 100 (63.3) |
| More than 1 race | 3 (3.9) | 6 (7.4) | 9 (5.7) |
| Other, unknown, or not reported | 3 (3.9) | 3 (3.7) | 6 (3.8) |
| Hispanic or Latino ethnicity, No. (%) | 11 (14.3) | 9 (11.1) | 20 (12.7) |
| Education above high school, No. (%) | 69 (89.6) | 75 (92.6) | 144 (91.1) |
| Married, No. (%) | 19 (24.7) | 17 (21.0) | 36 (22.8) |
| Body mass index, mean (SD) | 30.45 (9.772) | 29.40 (6.688) | 29.91 (8.314) |
| **Military status, No. (%)** |  |  |  |
| Active duty | 1 (1.3) | 1 (1.2) | 2 (1.3) |
| Military retiree | 7 (9.1) | 9 (11.1) | 16 (10.1) |
| Nonmilitary | 69 (89.6) | 71 (87.7) | 140 (88.6) |
| PCL-5 total score, mean (SD) | 52.5 (12.37) | 53.0 (10.94) | — |
| CAPS-5 total score, mean (SD) | 38.3 (8.95) | 41.5 (12.04) | — |
| PHQ-9 total score, mean (SD) | 13.0 (5.63) | 13.4 (6.06) | — |
| PSQI total score, mean (SD) [n] | 10.6 (3.65) [21] | 11.0 (3.23) [20] | — |
| ESS total score, mean (SD) | 8.3 (4.91) | 7.8 (4.14) | — |
| AUDIT-C total score, mean (SD) | 1.7 (1.53) | 1.7 (1.63) | — |
| Any concomitant medication started before first study treatment, No. (%) | 56 (72.7) | 59 (72.8) | 115 (72.8) |
| Any exclusionary or restricted concomitant medication, No. (%) | 21 (27.3) | 28 (34.6) | 49 (31.0) |
| Restricted NDRI | 8 (10.4) | 15 (18.5) | 23 (14.6) |
| Restricted QBDZ | 1 (1.3) | 0 | 1 (0.6) |
| Restricted SSRI | 11 (14.3) | 14 (17.3) | 25 (15.8) |
| Restricted SNRI | 4 (5.2) | 4 (4.9) | 8 (5.1) |
| Exclusionary anticonvulsant | 0 | 1 (1.2) | 1 (0.6) |
| Exclusionary benzodiazepine | 0 | 1 (1.2) | 1 (0.6) |
| Ongoing concomitant treatment, No. (%) | 5 (6.5) | 12 (14.8) | 17 (10.8) |

Abbreviations: AUDIT-C, Alcohol Use Disorders Identification Test-Consumption; CAPS-5, Clinician-Administered PTSD Scale for DSM-5; ESS, Epworth Sleepiness Scale; NDRI, norepinephrine-dopamine reuptake inhibitor; PCL-5, PTSD Checklist for DSM-5; PHQ-9, Patient Health Questionnaire-9; PSQI, Pittsburgh Sleep Quality Index; QBDZ, quasi-benzodiazepine; SNRI, serotonin-norepinephrine reuptake inhibitor; SSRI, selective serotonin reuptake inhibitor. Specific medications comprising the restricted medication categories are described in the eMethods in Supplement 1. An exclusionary medication can appear when reported during daily treatment updates or relevant followup data collections. There was one instance of gabapentin and one instance of alprazolam. See eTable 1 for details of ongoing concomitant treatments, which included psychotherapy-related care (cognitive behavioral therapy, EMDR, group therapy, psychiatric or psychiatry treatment, psychotherapy, talk therapy including DBT or treatment with a psychologist, and other therapy), as well as acupuncture, chiropractic care, and CPAP equipment. Education above high school includes some college, associate degree, bachelor's degree, and graduate or professional degree. PSQI was available only for the early cohort shown by the bracketed denominators.

### Study Procedures and Intervention

Ten minutes of resting-state EEG and ECG were acquired before treatment from the 19 scalp locations of the International 10/20 electrode placement system. These data were used by the MeRT system to derive each participant’s personalized stimulation pulse rate within the alpha range. Active treatment was delivered at the protocol-specified dorsomedial prefrontal cortex (Fz) target location using a MagPro R30 or X100 stimulator and an air-core figure-8 butterfly coil at 80% of resting motor threshold. Participants received 1 session per day and up to 5 sessions per week, for a maximum of 25 sessions over 5 to 6 weeks; depending on personalized pulse rate, each session delivered from 1440 pulses (8 Hz) to 2340 pulses (13 Hz). Detailed EEG/ECG acquisition, artifact processing, protocol determination, motor-threshold fallback, and tolerability procedures are provided in the eMethods in Supplement 1.

### Randomization and Blinding

Randomization occurred immediately before the first treatment in a 1:1 ratio, stratified by clinical site, using randomly permuted variable block sizes; allocation procedures differed between the 2 CRO phases and are detailed in Supplement 1. Participants, site investigators, coordinators, clinical raters, and blinded monitoring personnel were unaware of treatment assignment; treating technicians necessarily knew assignment but did not perform efficacy assessments. The CAPS-5 and C-SSRS were administered remotely by study-trained and study-certified mental health professionals from the centralized Psychological Resource Core. The Sham condition used an unengaged coil while an engaged coil discharged out of view, preserving individualized pulse-train sound and other procedural features. Detailed allocation-concealment, sham, communication, and blinding-assessment procedures are provided in the eMethods in Supplement 1.

### Outcomes and Safety

Direct measures of PTSD severity were the changes in PCL-5 and CAPS-5 total severity scores. The primary outcome was change in PCL-5 total score from Screening to F2. Change in CAPS-5 total score from Screening to F2 was prespecified for analysis after the PCL-5 primary outcome. Additional prespecified clinical outcomes included the PHQ-9, ESS, PSQI, and AUDIT-C. The C-SSRS was summarized descriptively. Exploratory EEG outcomes included alpha-band power and posterior alpha coherence. Safety outcomes included treatment-emergent adverse events, serious adverse events, events leading to treatment discontinuation, deaths, and clinically meaningful changes in vital signs. Additional outcome and safety-assessment details are provided in the eMethods in Supplement 1.

### Sample Size and Statistical Analysis

The planned sample size was 152 randomized participants, with a target of 136 completers, providing 82% power to detect a standardized between-group effect of 0.50 for Screening-to-F2 PCL-5 change at a 2-sided type I error rate of 0.05. A prespecified blinded sample-size reassessment did not result in an increase; 158 participants ultimately were randomized because candidates already undergoing Screening were permitted to enroll when recruitment stopped.

The prespecified efficacy population was intention-to-treat. The primary PCL-5 analysis used baseline-adjusted linear regression with Screening PCL-5 score and treatment group as independent variables and 25 multiply imputed data sets under a missing-at-random assumption. A prespecified tipping-point analysis evaluated sensitivity to departures from that assumption, and treatment-by-site interaction assessed heterogeneity across sites. Multiplicity was controlled hierarchically, with the primary PCL-5 tested first at 2-sided α =0.05. After alpha propagation,^20^ CAPS-5, PHQ-9, ESS, PSQI, and AUDIT-C were evaluated using prespecified regression methods (detail in Supplement 1) and then assessed using the prespecified Benjamini-Hochberg procedure^21^; C-SSRS findings were summarized descriptively and were not included in multiplicity-controlled hypothesis testing. CAPS-5 was subsequently analyzed with a corresponding baseline-adjusted model and 25 multiply imputed data sets to make this analysis consistent with the PCL-5 primary analysis. Post hoc analyses included Cohen *d* effect sizes, PCL-5 durability and CAPS-5 remission. Additional sample-size, imputation-model, GEE, multiplicity, and post hoc analysis details are provided in the eMethods in Supplement 1. Analyses were performed using SAS version 9.4.

## Results

### Participant Disposition and Treatment Exposure

A total of 714 individuals were screened and 556 did not proceed to randomization; 158 participants were randomized, 77 to Active treatment and 81 to Sham. All were included in the intention-to-treat (ITT) population. At least 80% of assigned treatments were completed by 67 Active and 70 Sham participants (86.7% overall). 74 Active participants (96.1%) and 78 Sham participants (96.3%) received 1 or more assigned treatments without permanently discontinuing early; 3 participants in each group permanently discontinued treatment early. Treatment exposure was similar between groups, with a mean (SD) of 21.8 (6.47) sessions in the Active group and 21.7 (6.92) in the Sham group. 67 Active and 69 Sham participants provided PCL-5 main outcome data at F2 (86.1% overall). The protocol-defined definition of a completer was receipt of at least 80% of assigned study treatments, provision of PCL-5 data at F2, and absence of any major protocol deviation (65 Active and 68 Sham participants were completers - 84.2% overall).

### Baseline Characteristics and Concomitant Treatments

The mean (SD) age was 40.1 (9.59) years, 121 participants (76.6%) were women, and 140 (88.6%) were classified as nonmilitary. Baseline demographic and clinical characteristics were similar between groups. Concomitant non-neuromodulatory treatments were reported for 5 Active participants (6.5%) and 12 Sham participants (14.8%). Medications meeting the study definition of concomitant use before the first study treatment were reported for 56 Active participants (72.7%) and 59 Sham participants (72.8%); restricted permissible medication classes were recorded for 21 Active participants (27.3%) and 28 Sham participants (34.6%) (Table 1; eTable 1 in Supplement 1).

### Outcomes

In the prespecified primary ITT analysis PCL-5 scores improved significantly more in the Active group than in the Sham group. Adjusted least-squares mean (SE) change from Screening to F2 was -27.40 (1.667) in the Active group and -22.78 (1.645) in the Sham group, yielding an adjusted between-group difference of -4.62 points (SE, 2.305; 95% CI, -9.14 to -0.10; *P* = .0449; Cohen *d* = - 0.332).

Among the five prespecified additional clinical outcomes only the CAPS-5 displayed statistically significant treatment-related changes. No statistically significant treatment effects were observed for the PHQ-9, ESS, PSQI, or AUDIT-C. C-SSRS category frequencies were summarized descriptively rather than tested inferentially (eTable 4 in Supplement 1). For the subsequent CAPS-5 analysis, adjusted least-squares mean (SE) change was -20.91 (1.499) in the Active group and -13.49 (1.511) in the Sham group, an adjusted between-group difference of -7.42 points (SE, 2.156; 95% CI, -11.65 to -3.19; *P* = .0006; Cohen *d* = -0.577). In a post hoc analysis, CAPS-5 remission at F2 occurred in 45 of 66 Active participants (68.2%) and 31 of 68 Sham participants (45.6%) (*P* = .008). CAPS-5 symptom-cluster results and multiplicity details are provided in Supplement 1 (eTable 3 and eResults) indicating that 4 of the 5 prespecified cluster comparisons met the multiplicity criterion; arousal/reactivity did not.

The PCL-5 treatment-by-site interaction was not statistically significant (*P* = .50). The prespecified tipping-point analysis indicated that the primary result was sensitive to a modest departure from the missing at random assumption (eTable 2 in Supplement 1).

**Table 2.** Efficacy Outcomes at the End of Blinded Treatment.

| **Outcome** | **Active MeRT (N = 77)** | **Sham MeRT (N = 81)** | **Adjusted Between-Group Difference (Active - Sham)** | **95% CI** | **P Value** | **Cohen d** |
|---|---|---|---|---|---|---|
| **PCL-5 Primary Outcome** |  |  |  |  |  |  |
| Screening, observed mean (SD) | 52.5 (12.37) | 53.0 (10.94) | NA | NA | NA | NA |
| F2, observed mean (SD) | 25.2 (15.54) | 30.2 (15.14) | NA | NA | NA | NA |
| Observed change from Screening, mean (SD) | -27.3 (15.38) | -22.9 (14.29) | NA | NA | NA | NA |
| **Adjusted ITT change, LS mean (SE)** | -27.40 (1.667) | -22.78 (1.645) | -4.62 (2.305) | -9.14 to -0.10 | .0449 | -0.332 |
| **CAPS-5** |  |  |  |  |  |  |
| Screening, observed mean (SD) | 38.3 (8.95) | 41.5 (12.04) | NA | NA | NA | NA |
| F2, observed mean (SD) | 18.1 (12.97) | 27.4 (14.75) | NA | NA | NA | NA |
| Observed change from Screening, mean (SD) | -20.2 (11.69) | -14.2 (14.74) | NA | NA | NA | NA |
| **Adjusted ITT change, LS mean (SE)** | -20.91 (1.499) | -13.49 (1.511) | -7.42 (2.156) | -11.65 to -3.19 | .0006 | -0.577 |
| **Post Hoc CAPS-5 Remission Analysis** |  |  |  |  |  |  |
| **Outcome** | **Active MeRT** | **Sham MeRT** | **Risk Difference, Percentage Points** | **95% CI** | **Risk Ratio (95% CI)** | **P Value** |
| **CAPS-5 remission at F2, No./No. (%)** | 45/66 (68.2) | 31/68 (45.6) | 22.6 | 6.3 to 38.9 | 1.50 (1.10 to 2.03) | .008 |

Abbreviations: CAPS-5, Clinician-Administered PTSD Scale for DSM-5; CI, confidence interval; F2, end-of-blinded-treatment follow-up; ITT, intention to treat; LS, least squares; MI, multiple imputation; PCL-5, PTSD Checklist for DSM-5; SD, standard deviation; SE, standard error.
The PCL-5 and CAPS-5 ITT analyses each used a multiple imputation method, baseline-adjusted linear regression with 25 multiply imputed data sets under the missing-at-random assumption. The details of this procedure are presented in the Statistical Methods Section.  The labels "observed" and "change from Screening" reproduce the terminology used in the official multiple-imputation analysis tables.
Post hoc CAPS-5 remission was defined as a reduction of at least 6 points from Screening and an F2 CAPS-5 total score of less than 25.

**Table 3.** Treatment Exposure and Safety Outcomes.

| **Outcome** | **Active MeRT<br>(N = 77)** | **Sham MeRT<br>(N = 81)** | **Overall<br>(N = 158)** |
|---|---|---|---|
| **Treatment Exposure** |  |  |  |
| Received 20-25 treatment sessions, No. (%) | 67 (87.0) | 70 (86.4) | 137 (86.7) |
| Received all 25 treatment sessions, No. (%) | 47 (61.0) | 50 (61.7) | 97 (61.4) |
| Treatment sessions, mean (SD) | 21.8 (6.47) | 21.7 (6.92) | 21.7 (6.68) |
| Completed study treatment, No. (%) | 74 (96.1) | 78 (96.3) | 152 (96.2) |
| Treatment permanently terminated early, No. (%) | 3 (3.9) | 3 (3.7) | 6 (3.8) |
| **Safety Outcomes** |  |  |  |
| Any TEAE, No. (%); No. of events | 31 (40.3); 76 | 32 (39.5); 72 | 63 (39.9); 148 |
| Any serious TEAE, No. (%) | 0 | 0 | 0 |
| Any TEAE, maximum relationship definitely related, No. (%) | 5 (6.5) | 6 (7.4) | 11 (7.0) |
| Any TEAE, maximum relationship suspected, No. (%) | 12 (15.6) | 8 (9.9) | 20 (12.7) |
| Any TEAE, maximum relationship not related, No. (%) | 14 (18.2) | 18 (22.2) | 32 (20.3) |
| Any TEAE leading to withdrawal of study treatment, No. (%); No. of events | 2 (2.6); 2 | 1 (1.2); 1 | 3 (1.9); 3 |
| Any TEAE leading to death, No. (%) | 0 | 0 | 0 |
| **Preferred-Term TEAEs Occurring in at Least 5% of Either Group** |  |  |  |
| Anxiety | 8 (10.4) | 12 (14.8) | 20 (12.7) |
| Headache | 8 (10.4) | 8 (9.9) | 16 (10.1) |
| Depression | 4 (5.2) | 5 (6.2) | 9 (5.7) |
| Fatigue | 4 (5.2) | 2 (2.5) | 6 (3.8) |

Abbreviations: MedDRA, Medical Dictionary for Regulatory Activities; TEAE, treatment-emergent adverse event.
TEAEs were events with onset on or after the first study treatment and were coded using MedDRA version 25.0. Investigator-assessed relationship was collected as Definitely Related, Suspected, or Not Related. For the relationship rows, each participant is counted once at the maximum relationship level reported. Preferred terms are shown when reported in at least 5% of either treatment group.

Following the statistically significant Active–Sham difference at F2, post hoc analyses showed that PCL-5 scores in the Active group continued to decline at F3 and F4, extending 3 to 6 months from treatment initiation (eFigure 2 and eMethods in Supplement 1).

Exploratory EEG findings are reported in the eResults and eFigure 1 in Supplement 1.

**Figure 1.**
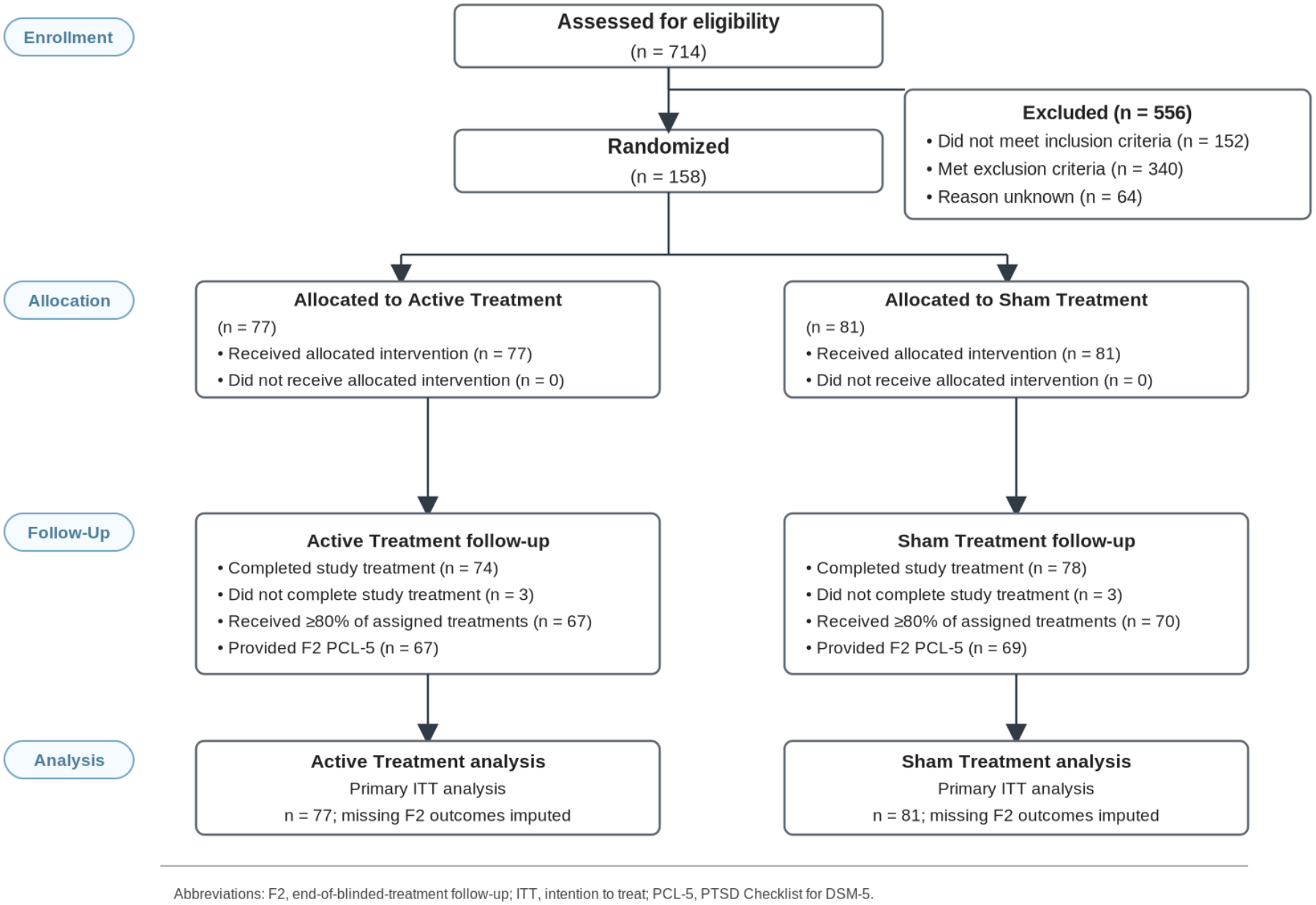
CONSOPRT Participant Flow Diagram.

### Safety

Treatment-emergent adverse events were reported by 31 of 77 Active participants (40.3%; 76 events) and 32 of 81 Sham participants (39.5%; 72 events). No serious treatment-emergent adverse events and no deaths occurred. Treatment-emergent adverse events led to withdrawal of study treatment in 2 Active participants (2.6%) and 1 Sham participant (1.2%). The most common preferred-term adverse events were anxiety and headache, with no clinically meaningful group pattern in vital signs during treatment.

### Participant Blinding

Assignment-guess distributions did not differ significantly between groups at F1 (*P* = .6756) or F2 (*P* = .5712). The trial-wide James Blinding Index was 0.79 (95% CI, 0.72-0.86) at F1 and 0.63 (95% CI, 0.55-0.71) at F2. Bang Blinding Index results reflected modest excess identification of Active assignment, substantial participant uncertainty, and no systematic identification of Sham assignment. Detailed response distributions and blinding indices are shown in eResults and eTable 5 in Supplement 1.

## Discussion

### Principal Findings

In this multicenter, double-blind, randomized clinical trial, Active treatment produced statistically significantly greater improvement than Sham on both the participant-reported PCL-5 and the clinician-administered CAPS-5 outcomes. Concordant findings across participant- and clinician-administered measures strengthen confidence in the observed treatment effect. CAPS-5 symptom-cluster findings and the higher CAPS-5 remission rate further support the clinical relevance of the clinician-rated outcome.

### Clinical Significance of the Efficacy Findings

The mean PCL-5 reduction in the Active group was 27.4 points, substantially exceeding reported thresholds of approximately 9 to 12 points for clinically important within-person improvement.^22–24^ Because this within-group change includes both treatment-specific and nonspecific effects, the efficacy attributable specifically to treatment is more appropriately interpreted from the randomized Active–Sham comparison.

The standardized CAPS-5 treatment effect was within, and toward the upper end of, the range represented by pivotal placebo-controlled trials of the two FDA-approved PTSD pharmacotherapies, sertraline and paroxetine. The pivotal pharmacotherapy trials generally demonstrated modest incremental drug effects superimposed on substantial placebo-group improvement. Sertraline and paroxetine require ongoing systemic exposure and carry established adverse-effect and contraindication profiles, with the present intervention delivered as a finite treatment course associated with a favorable safety profile.^3–6^

### Sham Response and the Randomized Estimand

The substantial improvement observed in the Sham group was not surprising. Large placebo-group changes are well documented in PTSD and other psychiatric trials and may be amplified by baseline severity, repeated structured assessment, therapeutic contact, expectancy, and regression to the mean.^3–6,25^ These influences may be amplified in an intensive device trial with frequent visits, clinical interaction, symptom monitoring, and the credible possibility of receiving active treatment. Accordingly, the relevant efficacy estimand is the prespecified difference between Active treatment and the credible Sham control. Active treatment produced significantly greater improvement despite the substantial Sham response.

### Sham Credibility and Blinding Integrity

Because efficacy was estimated against a Sham condition, participant blinding was central to interpretation. The multidimensional Sham and standardized procedures were designed to limit inference from sensory and procedural cues, and blinding was formally evaluated with two indices. Sham-assigned participants did not systematically identify their assignment, and James indices reflected substantial overall uncertainty.^26–28^ These findings support preservation of participant blinding and reduce concern that differential recognition principally explains the between-group findings.

### Additional Clinical Outcomes

Null findings for depression, daytime sleepiness, sleep quality, and alcohol use should be interpreted in light of eligibility-related range restriction and, for PSQI, the small early-study subset. C-SSRS findings were descriptive; interpretation is constrained by the trial exclusion of participants with elevated suicide risk and the resulting sparse upper-severity categories. Additional interpretation of these outcomes is provided in the eDiscussion in Supplement 1.

### Safety and Feasibility

No serious TEAEs or other serious adverse events, including deaths, occurred. Treatment was generally well tolerated, with similar TEAE rates between groups and high treatment completion. Frequent clinic visits over as many as 6 weeks nevertheless impose a practical burden that may affect accessibility and implementation. Future studies could evaluate whether accelerated treatment schedules can reduce this burden while preserving effectiveness and tolerability.

### Strengths and Limitations

Trial strengths include its multicenter randomized design, rigorous eligibility review, centralized training and quality control for psychiatric assessments, stable-background-treatment requirements, multidimensional Sham procedure, formal blinding assessment at 2 time points, and concordant participant-reported and clinician-administered findings. Protocol-permissible stable medications and concomitant treatments increase clinical relevance by reflecting usual treatment contexts in chronic PTSD.

Several limitations should be considered. Eligibility criteria, including exclusion of participants with major depressive disorder, elevated suicide risk, early childhood index trauma, selected medical or neurologic conditions, prior rTMS exposure, and certain unstable or prohibited medications, limit generalizability to broader and more comorbid PTSD populations. The sample was predominantly female, consistent with the higher prevalence of PTSD among women; consequently, the trial provides less precise information about treatment effects in males. Finally, treating technicians were necessarily unblinded, and Active and Sham sensory experiences could not be identical, although personnel separation, standardized communication procedures, and the formal blinding results reduce concern that these features account for the efficacy findings at F2.

### Conclusions

This multicenter randomized clinical trial demonstrated the efficacy of personalized biometrics-guided TMS, with statistically significant and clinically meaningful improvement relative to Sham on participant-reported and clinician-administered PTSD symptom measures, a favorable safety profile, and formal evidence supporting preservation of participant blinding. CAPS-5 remission and PCL-5 durability post hoc analyses also suggest clinical benefit. The magnitude of the clinician-rated effect compared favorably with effects reported in pivotal trials of FDA-approved PTSD pharmacotherapies. This pivotal trial supported FDA clearance in June 2026 (K260402) under FDA’s Breakthrough Devices Program. These findings support personalized biometrics-guided TMS as a safe and effective nonpharmacologic treatment option for adults with PTSD.

## Data Availability

All data collected during the present study are not available.

## Acknowledgments

The authors acknowledge the participants who volunteered for the study and the individuals who contributed to its independent oversight. Brenna Rosenberg Emery, MD, served as independent Medical Monitor and as a member of the independent Data and Safety Monitoring Board (DSMB), providing medical safety oversight and contributing to the development of psychiatric safety procedures and refinement of study data-collection instruments. Nancy Temkin, PhD, Chair of the DSMB, participated with the study statisticians in refining the statistical analysis plan. Naresh Punjabi, MD, PhD, and Ausaf Bari, MD, PhD, served as DSMB members and contributed to oversight of participant safety and study conduct. All members of the DSMB remained blinded to efficacy data during the conduct of the trial.

The authors acknowledge the contribution to study conduct and data collection of all research staff at the clinical sites. We also acknowledge administrative support and coordination, provided by employees and contractors of the sponsor organizations.

AG, DK, MPL, BT, EZ, were paid consultants to Wave Neuroscience and were blinded to the data with the exception of the biostatisticians (BT and EZ).

The MeRT pivotal trial was funded by Texas A&M University and Wave Neuroscience, Newport Beach, California. Wave Neuroscience served as the FDA Investigational Device Exemption sponsor.

The views expressed in this article are those of the authors and do not necessarily reflect the position or policy of the Department of Veterans Affairs or the United States government.

## Box. Eligibility Criteria

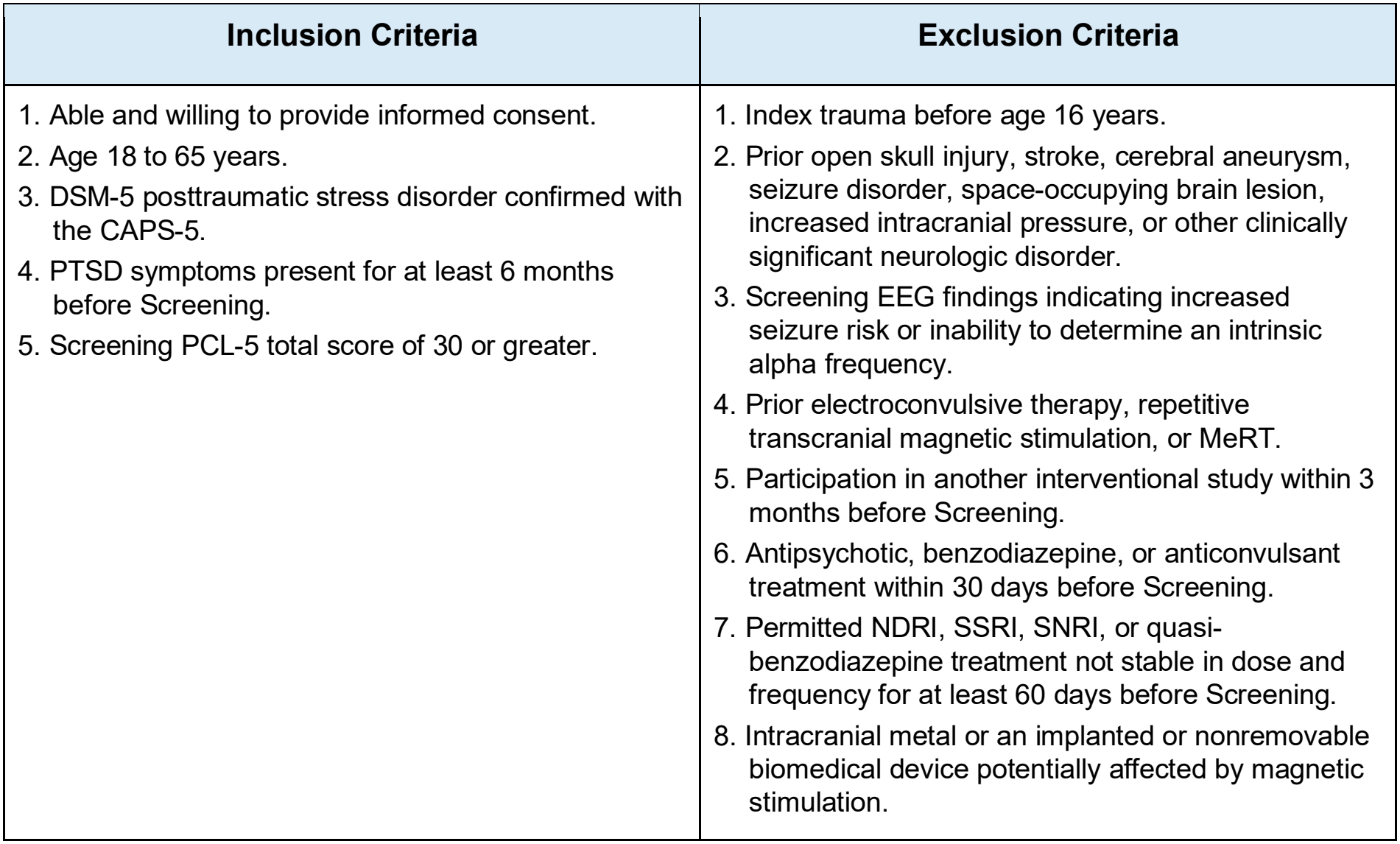
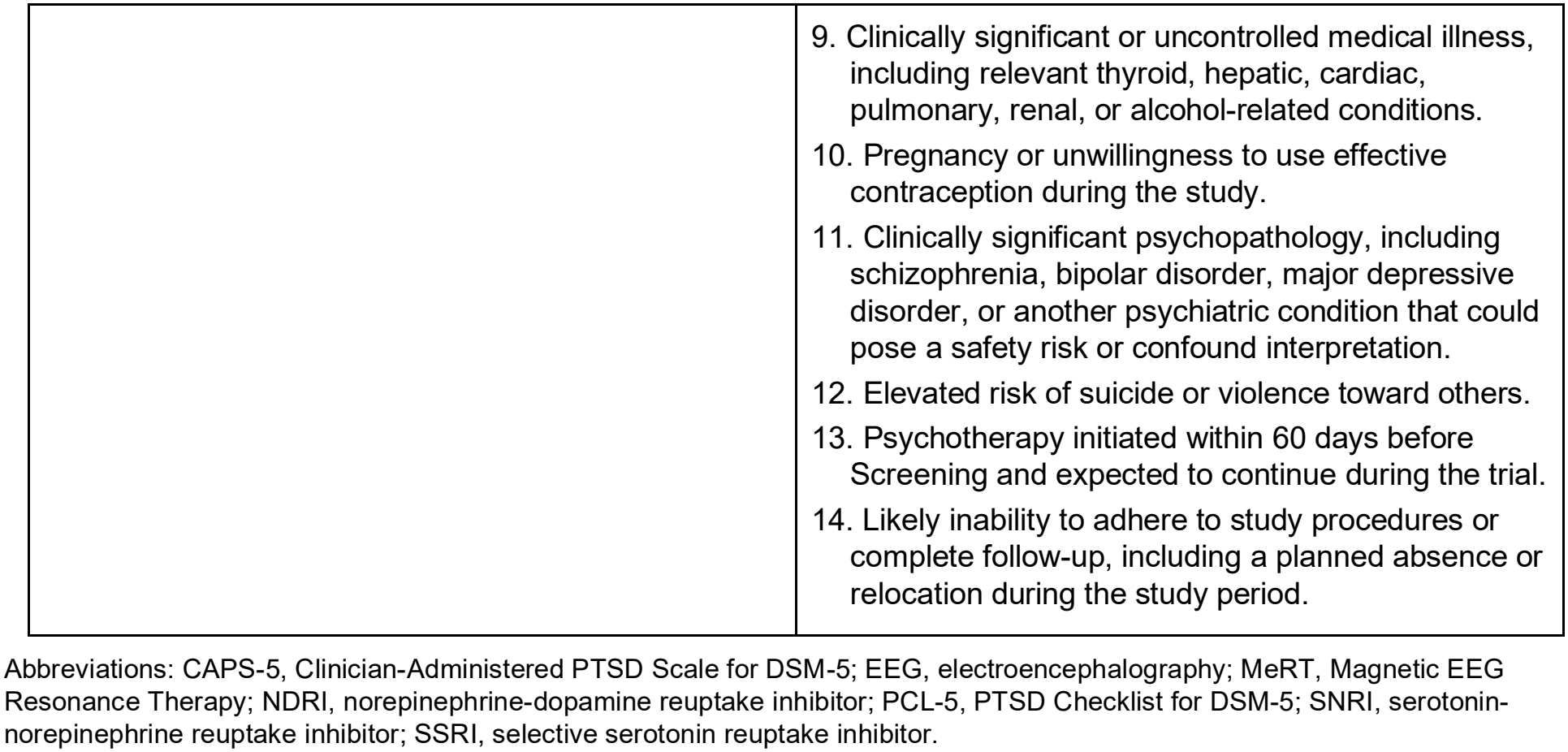

## References

1. Davis LL, Schein J, Cloutier M, et al. The Economic Burden of Posttraumatic Stress Disorder in the United States From a Societal Perspective. J Clin Psychiatry. 2022;83(3):21m14116. doi:10.4088/JCP.21m14116

2. Fulton JJ, Calhoun PS, Wagner HR, et al. The prevalence of posttraumatic stress disorder in Operation Enduring Freedom/Operation Iraqi Freedom (OEF/OIF) Veterans: A meta-analysis. J Anxiety Disord. 2015;31:98–107. doi:10.1016/j.janxdis.2015.02.003

3. Brady K, Pearlstein T, Asnis GM, et al. Efficacy and Safety of Sertraline Treatment of Posttraumatic Stress Disorder: A Randomized Controlled Trial. JAMA. 2000;283(14):1837. doi:10.1001/jama.283.14.1837

4. Davidson JRT, Rothbaum BO, Van Der Kolk BA, Sikes CR, Farfel GM. Multicenter, Double-blind Comparison of Sertraline and Placebo in the Treatment of Posttraumatic Stress Disorder. Arch Gen Psychiatry. 2001;58(5):485. doi:10.1001/archpsyc.58.5.485

5. Marshall RD, Beebe KL, Chase M. Efficacy and safety of paroxetine treatment for chronic posttraumatic stress disorder. J Clin Psychiatry. 2001;62(11):860–868.

6. Tucker P, Zaninelli R, Yehuda R, Ruggiero L, Dillingham K, Pitts C. Paroxetine in the Treatment of Chronic Posttraumatic Stress Disorder: Results of a Placebo-Controlled, Flexible-Dosage Trial. J Clin Psychiatry. Published online 2001.

7. Watts BV, Schnurr PP, Mayo L, Young-Xu Y, Weeks WB, Friedman MJ. Meta-Analysis of the Efficacy of Treatments for Posttraumatic Stress Disorder. J Clin Psychiatry. 2013;74(06):e541–e550. doi:10.4088/JCP.12r08225

8. Berlim MT, Van Den Eynde F. Repetitive Transcranial Magnetic Stimulation over the Dorsolateral Prefrontal Cortex for Treating Posttraumatic Stress Disorder: An Exploratory Meta-Analysis of Randomized, Double-Blind and Sham-Controlled Trials. Can J Psychiatry. 2014;59(9):487–496. doi:10.1177/070674371405900905

9. Isserles M, Tendler A, Roth Y, et al. Deep Transcranial Magnetic Stimulation Combined With Brief Exposure for Posttraumatic Stress Disorder: A Prospective Multisite Randomized Trial. Biol Psychiatry. 2021;90(10):721–728. doi:10.1016/j.biopsych.2021.04.019

10. Belsher BE, Beech EH, Reddy MK, et al. Advances in repetitive transcranial magnetic stimulation for posttraumatic stress disorder: A systematic review. J Psychiatr Res. 2021;138:598–606. doi:10.1016/j.jpsychires.2021.05.011

11. Petrosino NJ, Cosmo C, Berlow YA, Zandvakili A, Van ‘T Wout-Frank M, Philip NS. Transcranial magnetic stimulation for post-traumatic stress disorder. Ther Adv Psychopharmacol. 2021;11:20451253211049921. doi:10.1177/20451253211049921

12. Thut G, Veniero D, Romei V. Rhythmic TMS causes local entrainment of natural oscillatory signatures. Curr Biol. 2011;21(14):1176–1185.

13. Petrosino NJ, Van Horn JD, Irimia A. The stability of individual alpha frequency as a neurophysiological trait. Front Hum Neurosci. 2018;12:451.

14. Cook IA, Petrosino NJ, Oberman LM. Assessing the fidelity of Intrinsic Alpha Frequency as a biomarker. Clin Neurophysiol. 2019;130(10):1934–1942.

15. Leuchter AF, Cook IA, Jin Y, Phillips B. The relationship between brain oscillatory activity and therapeutic effectiveness of transcranial magnetic stimulation in the treatment of major depressive disorder. Front Hum Neurosci. 2013;7. doi:10.3389/fnhum.2013.00037

16. Okazaki YO, Nakagawa Y, Mizuno Y, Hanakawa T, Kitajo K. Frequency- and Area-Specific Phase Entrainment of Intrinsic Cortical Oscillations by Repetitive Transcranial Magnetic Stimulation. Front Hum Neurosci. 2021;15:608947. doi:10.3389/fnhum.2021.608947

17. Trajkovic J, Sack AT, Romei V. EEG-based biomarkers predict individual differences in TMS-induced entrainment of intrinsic brain rhythms. Brain Stimulat. 2024;17(2):224–232. doi:10.1016/j.brs.2024.02.016

18. Weathers FW, Bovin MJ, Lee DJ, et al. The Clinician-Administered PTSD Scale for DSM–5 (CAPS-5): Development and initial psychometric evaluation in military veterans. Psychol Assess. 2018;30(3):383–395. doi:10.1037/pas0000486

19. Blevins CA, Weathers FW, Davis MT, Witte TK, Domino JL. The Posttraumatic Stress Disorder Checklist for DSM-5 (PCL-5): Development and Initial Psychometric Evaluation. J Trauma Stress. 2015;28(6):489–498. doi:10.1002/jts.22059

20. Dmitrienko A, Tamhane AC, Wang X, Chen X. Stepwise Gatekeeping Procedures in Clinical Trial Applications. Biom J. 2006;48(6):984–991. doi:10.1002/bimj.200610274

21. Hochberg Y, Benjamini Y. More powerful procedures for multiple significance testing. Stat Med. 1990;9(7):811–818. doi:10.1002/sim.4780090710

22. Jacobson NS, Truax P. Clinical significance: A statistical approach to defining meaningful change in psychotherapy research. J Consult Clin Psychol. 1991;59(1):12–19. doi:10.1037/0022-006X.59.1.12

23. Marx BP, Thompson-Hollands J, Lee DJ. Reliable change and minimum clinically important difference on the PTSD Checklist-5 (PCL-5). J Trauma Stress. 2022;35(1):155–166.

24. Blanchard BE, Johnson M, Campbell SB, et al. Minimal important difference metrics and test– retest reliability of the PTSD Checklist for DSM -5 with a primary care sample. J Trauma Stress. 2023;36(6):1102–1114. doi:10.1002/jts.22975

25. Bschor T, Nagel L, Unger J, Schwarzer G, Baethge C. Differential Outcomes of Placebo Treatment Across 9 Psychiatric Disorders: A Systematic Review and Meta-Analysis. JAMA Psychiatry. 2024;81(8):757. doi:10.1001/jamapsychiatry.2024.0994

26. Bang H, Ni L, Davis CE. Assessment of blinding in clinical trials. Control Clin Trials. 2004;25(2):143–156. doi:10.1016/j.cct.2003.10.016

27. Bang H, Flaherty SP, Kolahi J, Park J. Blinding assessment in clinical trials: A review of statistical methods and a proposal of blinding assessment protocol. Clin Res Regul Aff. 2010;27(2):42–51. doi:10.3109/10601331003777444

28. James KE, Bloch DA, Lee KK, Kraemer HC, Fuller RK. An Index for Assessing Blindness in a Multi-Centre Trial. Stat Med. 1996;15(13):1421–1434. doi:10.1002/(SICI)1097-0258(19960715)15:13<1421::AID-SIM266>3.0.CO;2-H

