## Supplement 1 for "Biometrics-Guided Magnetic EEG Resonance Therapy for Posttraumatic Stress Disorder"

#### Supplementary Methods, Results, Discussion, Tables, and Figures

#### Contents



eMethods. Additional Study Methods

eResults. Additional Study Results

eDiscussion. Additional Interpretation

eTable 1. Concomitant Non-Neuromodulatory Treatments by Randomized Group

eTable 2. Prespecified Tipping-Point Sensitivity Analysis of the Primary PCL-5 Outcome

eTable 3. CAPS-5 Symptom-Cluster Analyses With Benjamini-Hochberg Multiplicity Control

eTable 4. Clinical Outcomes

eTable 5. Participant Blinding

eFigure 1. Exploratory EEG Alpha Power, Posterior Coherence, and Clinical Change

eFigure 2. Observed PCL-5 Scores Through Long-Term Follow-up Among Participants Randomized to Active Treatment

eReferences



#### eMethods. Additional Study Methods

##### Recruitment, Screening, and Study Conduct

Recruitment outreach included targeted internet and social-media advertising. Interested persons underwent preliminary eligibility screening before formal consent. Initial consent and portions of screening were completed remotely by site coordinators, with in-clinic procedures used for physical and neurologic safety assessments, motor-threshold determination, electroencephalography (EEG), electrocardiography (ECG), and treatment.

The trial began during the COVID-19 pandemic, with infection-control measures that included symptom screening, physical barriers, reduced time in clinical facilities, and procedures for temporary site closure and return. Early participant-reported and interviewer-administered data were entered remotely into the electronic data-capture system. The study subsequently transitioned to a second clinical research organization, a new database, and paper-based in-person data collection, while standardized psychiatric interviews continued by secure videoconference.

##### Concomitant Treatment

The protocol was designed to evaluate MeRT in a clinically characterized population while minimizing changes in concurrent treatment that could confound the blinded comparison. Antipsychotic medications, benzodiazepines, and anticonvulsants were deemed exclusionary medications and were prohibited within 30 days before Screening. Additional medications were restricted; i.e., permissible on the condition that dose and dosing frequency had been stable for at least 60 days before Screening and were intended to remain unchanged through F2. These were norepinephrine-dopamine reuptake inhibitors, selective serotonin reuptake inhibitors, serotonin-norepinephrine reuptake inhibitors, or quasi-benzodiazepines. Participants could enroll only if the stable regimen conditions were met. Among concomitant medications classified as restricted NDRIs in the study medication coding, observed preferred drug names included bupropion, bupropion hydrochloride, bupropion hydrochloride/dextromethorphan hydrobromide, lisdexamfetamine mesilate, and methylphenidate. The single restricted quasi-benzodiazepine observed was eszopiclone. Medication coding was based on the WHO Drug Dictionary. Ongoing psychotherapy was permitted when it had begun at least 60 days before Screening and was expected to remain unchanged during the blinded phase. Concomitant medications and non-neuromodulatory treatments were recorded throughout the study.

#### EEG and ECG Acquisition and Protocol Determination

As part of eligibility determination, participants underwent standardized resting-state EEG and ECG. A 19-channel electrode cap positioned according to the International 10/20 system was used with the WR19 recording system (Zeto. Inc). Participants were seated in a quiet room with eyes closed. Approximately 10 minutes of resting EEG and ECG were recorded, during which electrode impedances were maintained below 10 kΩ. A single additional electrode was affixed for the acquisition of ECG data. Data were acquired at a sampling rate of 500 Hz. Physiologic and nonphysiologic artifacts (e.g., lateral and horizontal eye movement, electromyography muscle activity) were identified for removal to ensure EEG data quality. EEG recordings with 1-2 minutes of artifact-free data were required for use in the algorithm for protocol determination. If the recording did not reach this criterion, the recording was repeated.

The MeRT system uses an AI-derived multivariate algorithm to identify the individual’s endogenous oscillatory rhythm (rate) from artifact-free EEG and ECG data and determines the personalized stimulation pulse rate between 8 and 13 Hz. EEG and ECG recordings were repeated approximately every 10 treatments and at the end of treatment; an updated personalized pulse rate could be used after processing. The resulting pulse rate was used to prescribe stimulation at the Fz target.

#### Treatment Delivery

Treatment was delivered with a MagPro R30 or X100 stimulator and an air-core figure-8 butterfly coil positioned at the protocol-specified frontal target at Fz over the dorsomedial prefrontal region. The coil was secured with a pneumatic arm. Active stimulation was delivered at the participant's personalized pulse rate and at 80% of resting motor threshold. If motor threshold could not be established before output reached 70% of maximum machine output, the protocol-specified fallback output was used (56%). Stimulation intensity could be reduced according to a specified tolerability procedure if a participant reported discomfort; reduction was recorded.

Participants received 1 session per day and up to 5 sessions per week, for a maximum of 25 sessions over 5 to 6 weeks. Each 30-minute session consisted of 30 6-second trains, each followed by a 54-second intertrain interval. Depending on the personalized pulse rate, each session delivered between 1440 pulses at 8 Hz and 2340 pulses at 13 Hz.

Clinical sites and investigators were vetted by the clinical research organization for trial participation, and investigators met applicable regulatory qualification requirements. Treating technicians were required to complete IDE sponsor- and contractor-provided training and study certification in device operation, treatment delivery, and study procedures before providing treatment.

#### Randomization and Allocation Concealment

Randomization occurred immediately before the first treatment, after informed consent, completion of all Screening procedures, documentation of eligibility, and authorization to proceed. Participants were randomized 1:1 using site-stratified, randomly permuted variable block sizes of 2, 4, and 6. During the first clinical research organization phase, randomization was implemented through a commercial interactive web-response system and additionally stratified by persistent post-concussive symptom (PPCS) status. PPCS stratification was subsequently removed by protocol amendment after only 1 participant had been enrolled in the PPCS stratum. After transition to the second clinical research organization, the randomization sequence was generated by the Study Chair using a FORTRAN-based randomization program and provided to the clinical research organization as site-numbered allocation tables. The Study Chair had no access to participant identities and did not know how the site-specific tables would subsequently be used operationally. The clinical research organization controlled the allocation tables and provided treatment assignments only to the treating technician. Personnel responsible for enrollment and clinical assessment remained blinded to treatment assignment.

#### Blinding and Sham Conditions

Treating technicians necessarily knew the assignment but did not perform efficacy assessments. Clinical research organization personnel and study monitors were separated by function into those who did and did not need to know treatment assignment, with database permissions and study procedures restricting access to assignment and treatment-parameter information. The statistician performing the final efficacy analyses remained blinded until the SAP was accepted by the DSMB. The DSMB was blinded to efficacy.

The Medical Monitor was a member of the DSMB who received periodic assignment-blinded adverse event reports.

The Sham condition was designed to address visual, auditory, proprioceptive, procedural, and interpersonal sources of unblinding. Each treatment room contained an engaged coil and a second unengaged coil secured to the stimulator. A cloth barrier separated the participant from the stimulator and obscured coil connections. For Active treatment, the connected coil was positioned at the treatment site. For Sham treatment, the unengaged coil was positioned at the treatment site while the connected coil discharged out of view, so that all participants heard pulse trains at their own assigned personalized pulse rate. Sham-assigned participants also underwent simulated motor-threshold procedures. For documentation and masking of treatment-parameter records, Sham machine-output values were generated by the treating technician via a centrally supplied computer-based application.

Only rTMS-naïve participants were eligible for the trial. Participants were informed that perception of stimulation could vary with individual sensitivity and prescribed output and that they might or might not feel stimulation during motor-threshold determination or treatment. Participant-interacting personnel were trained and certified in standardized communication procedures to avoid conveying assignment clues - including scripted responses to anticipated questions.

#### Blinding Assessment

Participant blinding was evaluated at F1 and F2. At each assessment, participants indicated whether they believed they had received Active treatment, Sham treatment, or did not know. Blinding was assessed from the raw response distributions and with the arm-specific Bang Blinding Index and the trial-wide James Blinding Index.[1–3] Confidence limits were calculated for the indices. Because no single numerical cutoff establishes adequate blinding, the prespecified interpretation considered the indices, their confidence limits, the proportion responding “do not know,” and whether Sham-assigned participants systematically identified their assignment.

#### Clinical and Exploratory Outcomes

Direct measures of PTSD were the changes in PCL-5 and CAPS-5 total scores from Screening to F2. The primary outcome, the PCL-5, is a 20-item participant-reported measure of DSM-5 PTSD symptom severity.[4] The change in CAPS-5 total score[5] from Screening to F2 was prespecified for analysis and was analyzed after the PCL-5 was determined to be significant. Additionally, prespecified CAPS-5 symptom-cluster analyses evaluated intrusion, avoidance, negative alterations in cognition and mood, alterations in arousal and reactivity, and distress or impairment. CAPS-5 interviews were conducted remotely by trained and study-certified mental health professionals from the centralized Psychological Resource Core under supervision using standardized procedures.

Other clinical outcomes collected in this study included depressive symptoms measured with the Patient Health Questionnaire-9 (PHQ-9),[6] daytime sleepiness measured with the Epworth Sleepiness Scale (ESS),[7] global sleep quality measured with the Pittsburgh Sleep Quality Index (PSQI),[8] alcohol use measured with the Alcohol Use Disorders Identification Test-Consumption,[9] and suicidality measured with the Columbia-Suicide Severity Rating Scale (C-SSRS).[10] The C-SSRS was administered remotely at Screening and F2 by study-trained and study-certified qualified mental health professionals from the centralized Psychological Resource Core under the Director’s supervision using standardized procedures. The PSQI was administered to the first 41 participants; analyses were therefore based on this subset. PHQ-9, ESS, PSQI, and AUDIT-C were analyzed inferentially using the prespecified methods, whereas C-SSRS responses were summarized descriptively as counts and percentages by treatment group and visit and were not included in multiplicity-controlled hypothesis testing. Exploratory EEG outcomes included changes in alpha-band power and posterior alpha coherence and their relationships with clinical outcomes. Post hoc analyses in the results section of the main paper included standardized effect sizes (Cohen’s d) and CAPS-5 remission. PCL-5 durability (see eFigure 2) was assessed via post hoc analysis with regression of the Active group means at F2, F3, and F4, weighted by the inverse variance of each visit mean, with expected visit dates of 38, 90, and 180 days after treatment onset, respectively.

#### Safety Assessment

Adverse events were collected from the first study treatment through the protocol-defined safety follow-up and were coded by preferred term and system organ class. Investigators assessed severity, seriousness, relationship to study treatment, and whether an event resulted in interruption or discontinuation. Safety outcomes included treatment-emergent adverse events, adverse-event relationship to study treatment, serious adverse events, events leading to treatment discontinuation, deaths, and clinically meaningful changes in vital signs. Psychiatric safety procedures, including evaluation and management of acute PTSD symptoms and suicidality, were standardized across sites, overseen by the centralized Psychological Resource Core, and escalated as needed to the Medical Monitor.

#### Sample Size and Adaptive Design

The planned sample size was 152 randomized participants, with a target of 136 completers, to provide 82% power to detect a standardized between-group effect of 0.50 for the difference in Screening-to-F2 PCL-5 change. Calculations used a 2-sided type I error rate of 0.05 and an assumed standard deviation of 13.0 for pre−post PCL-5 differences, based on baseline variance estimates from multiple pilot studies and an assumed pre−post Pearson correlation of 0.50.[11,12]

The protocol included an a priori sample-size reassessment by an independent Data and Safety Monitoring Board blinded to treatment efficacy outcome results after at least 50% of planned completers had reached the primary outcome. The statistical group responsible for preparing the DSMB report presented the estimated pooled (across groups) standard deviation of PCL-5 change for DSMB review. The protocol permitted a recommendation to increase enrollment to a maximum of 176 randomized participants if the observed variance threatened the prespecified power. The observed pooled standard deviation remained within the protocol-defined range, and the DSMB did not recommend increasing the sample size. At no point in this study did DSMB members review efficacy data; thus, full nominal 2-sided alpha of .05 was retained for the end-of-study analyses. When recruitment was stopped, candidates already undergoing Screening were permitted to enroll if eligible, resulting in 158 randomized participants. The initial adaptive design also permitted an interim efficacy analysis that was not performed.

#### Statistical Analysis

The intention-to-treat (ITT) population included all randomized participants and was the prespecified population for efficacy inference. Safety outcomes were summarized descriptively by treatment group. Safety analyses included all randomized participants who received study treatment.

The prespecified primary efficacy analysis compared Screening-to-F2 change in PCL-5 total score between treatment groups in the ITT population using a baseline-adjusted linear regression model. Independent variables were Screening PCL-5 total score and treatment group. Missing F2 PCL-5 values were addressed using multiple imputation under a missing-at-random assumption.[13] Candidate predictors were evaluated using least absolute shrinkage and selection operator (LASSO) regression with 5-fold cross-validation.[14] The imputation model included PCL-5 total scores at Screening, F1, and F2; CAPS-5 total score at Screening and F2; CAPS-5 Criterion G scores at Screening and F2; and PHQ-9 total scores at Screening and F2. Imputation was performed separately within the Active and Sham groups. The prespecified analysis used 25 imputed data sets, generated using fully conditional specifications,[15] which were analyzed and combined using standard multiple-imputation rules.[13] The treatment effect was reported as the adjusted least-squares mean difference with standard error, 95% CI, 2-sided P value.

A prespecified tipping-point analysis assessed sensitivity of the primary PCL-5 result to departures from the missing-at-random assumption.[16] Heterogeneity of the treatment effect across clinical sites was evaluated using a treatment-by-site interaction.

Generalized estimating equations models[17] were used for repeated-measures analyses of the CAPS-5, PHQ-9, ESS, and PSQI. AUDIT-C change from Screening to F2 was analyzed using linear regression. The methods for adjustment and inclusion of covariates were specified in the statistical analysis plan. C-SSRS responses were summarized descriptively as counts and percentages by treatment group and visit; no inferential treatment comparison was performed for the C-SSRS.

Multiplicity for the inferentially analyzed clinical outcomes was controlled hierarchically. The primary PCL-5 outcome was tested first at a 2-sided $\alpha$ of 0.05. Upon finding statistical significance of the primary outcome, this $\alpha$ was carried forward to the other inferentially analyzed clinical outcomes (CAPS-5, ESS, PSQI, PHQ-9, and AUDIT-C),[18] which were evaluated using the prespecified Benjamini-Hochberg procedure.[19] Following a statistically significant CAPS-5 total-severity result, study $\alpha$ was carried forward to the CAPS-5 symptom-cluster analyses, which also were evaluated using the Benjamini-Hochberg procedure.[19] The C-SSRS was summarized descriptively and was not included in the multiplicity-controlled hypothesis testing.

The CAPS-5 outcome was subsequently analyzed using a baseline-adjusted linear regression model corresponding to the PCL-5 primary analysis, with Screening CAPS-5 total score and treatment group as independent variables. Missing F2 CAPS-5 values were addressed using 25 multiply imputed data sets under the missing-at-random assumption.[13] The CAPS-5 imputation model included PCL-5 total scores at Screening, F1, and F2; CAPS-5 total score and Criterion G scores at Screening and F2; PHQ-9 total scores at Screening and F2; and military status.

Post hoc standardized effect sizes for the PCL-5 and the CAPS-5 were calculated as Cohen d using the model-appropriate residual variance. In a post hoc analysis, CAPS-5 remission proportions were compared between groups using a binomial z test. All tests were 2-sided, with statistical significance defined as $P < .05$ except where multiplicity adjustment was applied. Statistical analyses were performed using SAS version 9.4.

### eResults. Additional Study Results

#### Site and Sensitivity Analyses

The treatment-by-site interaction was not statistically significant ($P = .50$), failing to provide statistical evidence of heterogeneity of the treatment effect across sites.

A prespecified tipping-point analysis of the primary endpoint indicated that missing data in the active group would have to be biased toward the sham mean by 0.9 units (approximately 0.56 SD units) before the observed clinical result would become non-significant. This was considered to represent a modest departure from the missing-at-random assumption (eTable 2).

#### Alpha Propagation Methods

Achieving statistical significance with the primary endpoint analysis allowed further inferential analyses of clinical outcomes using the alpha-propagation method.[18] The Benjamini-Hochberg procedure (BH) was applied to the nominal treatment P values for CAPS-5, ESS, PSQI, PHQ-9, and AUDIT-C, ordered from highest to lowest and compared with their corresponding BH critical values. The C-SSRS was summarized descriptively and was not included in this procedure. The clinician-administered CAPS-5 between-group difference met the prespecified multiplicity criterion.

#### CAPS-5 Symptom-Cluster Analyses

CAPS-5 symptom-cluster analyses were generally consistent with the total-score result. After application of the Benjamini-Hochberg procedure, the Active intervention was favored for intrusion symptoms ($P = .0005$), distress or impairment ($P = .0055$), negative alterations in cognition and mood ($P = .0061$), and avoidance symptoms ($P = .0117$). The difference for alterations in arousal and reactivity did not reach statistical significance ($P = .0773$) (eTable 3).

#### Other Clinical Outcomes

Between-group differences on the PHQ-9, Epworth Sleepiness Scale (ESS), Pittsburgh Sleep Quality Index (PSQI), and AUDIT-C were not statistically significant (eTable 4). C-SSRS responses were summarized descriptively by treatment group and visit.

At F2, wish to be dead was reported by 7 Sham participants (10.0%) and 7 Active participants (10.3%), and suicidal thoughts by 1 participant in each group (1.4% and 1.5%, respectively); no participants reported suicidal thoughts with method, suicidal intent, a specific plan, or suicidal behavior (eTable 4).

#### Exploratory EEG Outcomes

Exploratory EEG analyses included 123 participants with usable Screening and F2 EEG data (57 Active and 66 Sham). Baseline alpha-power topographies were similar between groups. At F2, the Active group showed greater anteriorization of alpha power, including increases in right frontomedial and occipital regions, whereas corresponding changes were not evident in the Sham group. Posterior alpha coherence did not differ between groups at Screening but differed at F2 ($P = .001$), and the between-group difference in Screening-to-F2 change was significant ($P = .049$). All comparisons between groups were conducted using 2-sided t tests. Descriptively, greater reductions in posterior alpha coherence tended to accompany greater PCL-5 improvement in the Active group ($r = .253$; 95% CI, −.04 to .50; $P = .09$), whereas little association was observed in the Sham group ($r = .022$; 95% CI, −.24 to .28; $P = .87$) (eFigure 1).

##### Participant Blinding Details

At F1, 24 Active participants (31.2%) and 18 Sham participants (22.2%) guessed that they had received Active treatment; 9 Active participants (11.7%) and 7 Sham participants (8.6%) guessed Sham, and 35 (45.5%) and 45 (55.6%), respectively, responded that they did not know. The distribution of observed guesses did not differ significantly between randomized groups ($P = .6756$). The trial-wide James Blinding Index was 0.79 (95% CI, 0.72-0.86). Bang Blinding Index values were 0.2206 in the Active group (1-sided lower 95% limit, 0.0888) and -0.1571 in the Sham group (1-sided upper 95% limit, -0.0440) (eTable 5).

At F2, 31 Active participants (40.3%) and 23 Sham participants (28.4%) guessed Active treatment; 12 Active participants (15.6%) and 19 Sham participants (23.5%) guessed Sham, and 23 (29.9%) and 26 (32.1%), respectively, responded that they did not know. Guess distributions again did not differ significantly between groups ($P = .5712$). The James Blinding Index was 0.63 (95% CI, 0.55-0.71). Bang Blinding Index values were 0.2879 in the Active group (1-sided lower 95% limit, 0.1352) and -0.0588 in the Sham group (1-sided upper 95% limit, 0.0980).

#### eDiscussion. Additional Interpretation

##### Additional Clinical Outcomes

Major depressive disorder and elevated suicide risk were exclusionary, narrowing baseline distributions and, for the C-SSRS, producing sparse upper-severity categories.[20,21] Because suicidal intent, specific plan, and recent suicidal behavior were exclusionary, upper-severity categories were absent or rare, producing range restriction and low base rates.[10,22] The post-treatment C-SSRS was collected primarily for clinical safety characterization rather than for a powered between-group hypothesis test; treatment effects on suicidality in a more at-risk population require targeted research. Baseline ESS means were toward the higher end of normal rather than excessive daytime-sleepiness range, leaving limited opportunity for improvement. The PSQI was discontinued after the first 41 participants, corresponding with migration from the first to the second CRO, yielding a low-power comparison. More generally, sleep outcomes need not change in parallel with global PTSD severity. In psychotherapy trials, Cognitive Processing Therapy and Prolonged Exposure improved sleep to some extent, but substantial residual sleep disturbance remained, supporting the view that sleep symptoms may require direct treatment even after effective PTSD therapy.[23] That literature provides clinical context for incomplete sleep improvement; however, the principal limitation of the present PSQI comparison is the small sample rather than evidence of a dissociation in this trial.

##### Exploratory Neurophysiological Findings

Exploratory EEG findings were consistent with a treatment-related neurophysiological signal but should not be treated as confirmatory. Active treatment was associated with increased alpha power, particularly in frontal regions, and with reductions in posterior alpha coherence; changes in posterior alpha coherence showed a descriptive association with PCL-5 improvement in the Active group but little association in the Sham group. Prior studies have reported reduced frontal or occipital alpha power and increased parietal alpha coherence in PTSD, patterns interpreted as reflecting altered cortical regulation and persistent trauma-related or self-referential processing.[24,25] The direction of the change with treatment in the present trial is compatible with change toward more normal brain function reflected in these features. These findings support further investigation and independent validation.

##### Post Hoc Durability Findings

PCL-5 scores among participants originally assigned to Active treatment were observed to continue declining. A weighted regression of Active-group PCL-5 means at F2, F3, and F4 was consistent with continued symptom reduction and further accrual. Interpretation of this uncontrolled post hoc trajectory is limited by reduced availability of later follow-up data; F4 was removed by protocol amendment during the trial, contributing to the smaller F4 cohort. Sham-assigned participants were not included in the longer-term trajectory because at the F3 and F4 data collections they could have declined, awaited, partially received, or completed open-label Active treatment, precluding an interpretable randomized comparison beyond F2.

#### Supplementary Tables and Figures

##### eTable 1. Concomitant Non-Neuromodulatory Treatments by Randomized Group

| Treatment | Active<br>N = 77<br>No. (%) | Sham<br>N = 81<br>No. (%) | Overall<br>N = 158<br>No. (%) |
| --- | --- | --- | --- |
| **Any concomitant non-neuromodulatory treatment** | **5 (6.5)** | **12 (14.8)** | **17 (10.8)** |
| Acupuncture | 0 | 1 (1.2) | 1 (0.6) |
| Chiropractic care | 1 (1.3) | 0 | 1 (0.6) |
| Cognitive behavioral therapy | 3 (3.9) | 2 (2.5) | 5 (3.2) |
| CPAP machine | 0 | 1 (1.2) | 1 (0.6) |
| CPAP mask | 0 | 1 (1.2) | 1 (0.6) |
| EMDR | 0 | 1 (1.2) | 1 (0.6) |
| Group therapy addiction recovery | 0 | 1 (1.2) | 1 (0.6) |
| Psychiatric treatment | 0 | 1 (1.2) | 1 (0.6) |
| Psychiatry treatment | 1 (1.3) | 0 | 1 (0.6) |
| Psychotherapy | 0 | 1 (1.2) | 1 (0.6) |
| Substance use disorder psychotherapy group | 0 | 1 (1.2) | 1 (0.6) |
| Talk therapy | 0 | 3 (3.7) | 3 (1.9) |
| Talk therapy (DBT) | 0 | 1 (1.2) | 1 (0.6) |
| Talk therapy with psychologist | 1 (1.3) | 0 | 1 (0.6) |
| Therapy | 0 | 1 (1.2) | 1 (0.6) |

Abbreviations: CPAP, continuous positive airway pressure; DBT, dialectical behavior therapy; EMDR, eye movement desensitization and reprocessing.

Participants could be represented in more than one concomitant-treatment category; category counts and percentages therefore should not be summed across rows.

A treatment was classified as concomitant when its start date was on or before the latest of the last study-treatment dose, F1 visit, or F2 visit date and its stop date was on or after the first study-treatment date.

##### eTable 2. Prespecified Tipping-Point Sensitivity Analysis of the Primary PCL-5 Outcome

| Analysis | Offset applied to imputed missing Active F2 values, points | Sham adjusted change, LS mean (SE) | Active adjusted change, LS mean (SE) | Active-Sham difference, LS mean (SE) | 95% CI | P value |
| --- | --- | --- | --- | --- | --- | --- |
| Primary MAR analysis | 0 | -22.78 (1.645) | -27.40 (1.667) | -4.62 (2.305) | -9.14 to -0.10 | .0449 |

| Analysis | Offset applied to imputed missing Active F2 values, points | Sham adjusted change, LS mean (SE) | Active adjusted change, LS mean (SE) | Active-Sham difference, LS mean (SE) | 95% CI | P value |
| --- | --- | --- | --- | --- | --- | --- |
| Tipping-point analysis: non-significant result | 1.0 | -22.78 (1.644) | -27.17 (1.650) | -4.39 (2.319) | -8.94 to 0.16 | .0585 |

**Abbreviations:** CI, confidence interval; F2, Follow-up 2; LS, least squares; MAR, missing at random; PCL-5, PTSD Checklist for DSM-5; SE, standard error.

**Note:** The prespecified tipping-point analysis added an unfavorable offset to imputed F2 PCL-5 values for Active-group participants with missing data and increased the offset toward the Sham response until the primary treatment comparison was no longer statistically significant. The non-significant analysis was at an offset of 1.0 point ($P=.0585$). The tipping point was approximately 0.9 PCL-5 points.

#### eTable 3. CAPS-5 Symptom-Cluster Analyses With Benjamini-Hochberg Multiplicity Control

| CAPS-5 symptom cluster | Nominal P value | Benjamini-Hochberg critical value | Significant after BH adjustment |
| --- | --- | --- | --- |
| Arousal and reactivity | .0773 | .05 | No |
| Avoidance | .0117 | .04 | Yes |
| Negative alterations in cognition and mood | .0061 | .03 | Yes |
| Distress or impairment | .0055 | .02 | Yes |
| Intrusion | .0005 | .01 | Yes |

**Abbreviation:** BH, Benjamini-Hochberg; CAPS-5, Clinician-Administered PTSD Scale for DSM-5.

**Note:** Rows are presented in the order used for the multiplicity procedure in the clinical study report (largest to smallest nominal P value). The Benjamini-Hochberg critical values shown are those used for the 5 prespecified CAPS-5 symptom-cluster comparisons. Under the prespecified procedure, avoidance and each subsequently listed cluster met the criterion for statistical significance; arousal and reactivity did not.

#### eTable 4. Clinical Outcomes

##### A. Continuous Clinical Outcomes

| Outcome | Active Screening, mean (SD) [n] | Sham Screening, mean (SD) [n] | Active F2 change, mean (SD) [n] | Sham F2 change, mean (SD) [n] | Nominal treatment P value | BH critical value | Significant after BH adjustment |
| --- | --- | --- | --- | --- | --- | --- | --- |
| ESS | 8.3 (4.91) [76] | 7.8 (4.14) [80] | -1.1 (4.86) [68] | -0.8 (3.73) [69] | .8904 | .05 | No |
| PSQI | 10.6 (3.65) [21] | 11.0 (3.23) [20] | -2.9 (2.34) [20] | -2.5 (2.53) [15] | .4824 | .04 | No |
| PHQ-9 | 13.0 (5.63) [77] | 13.4 (6.06) [81] | -5.4 (4.83) [67] | -4.8 (5.39) [71] | .4189 | .03 | No |
| AUDIT-C | 1.7 (1.53) [77] | 1.7 (1.63) [81] | -0.1 (1.48) [69] | -0.3 (1.21) [70] | .1126 | .02 | No |
| CAPS-5 | 38.3 (8.95) [77] | 41.5 (12.04) [81] | -20.0 (11.89) [66] | -14.5 (14.93) [68] | .0024 | 0.01* | Yes |

#### B. Columbia-Suicide Severity Rating Scale (C-SSRS), Descriptive Results

| Visit and item | Active MeRT No. (%) | Sham MeRT No. (%) |
| --- | --- | --- |
| **Screening** | | |
| Wish to be Dead | 19 (24.7) | 15 (18.5) |
| Suicidal Thoughts | 1 (1.3) | 2 (2.5) |
| Suicidal Thoughts with Method (without Specific Plan or Intent to Act) | 1 (1.3) | 2 (2.5) |
| Suicidal Intent (without Specific Plan) | 0 | 0 |
| Suicide Intent with Specific Plan | 0 | 0 |
| Suicide Behavior | 9 (11.7) | 12 (14.8) |
| **Follow-up Visit 2** | | |
| Wish to be Dead | 7 (10.3) | 7 (10.0) |
| Suicidal Thoughts | 1 (1.5) | 1 (1.4) |
| Suicidal Thoughts with Method (without Specific Plan or Intent to Act) | 0 | 0 |
| Suicidal Intent (without Specific Plan) | 0 | 0 |
| Suicide Intent with Specific Plan | 0 | 0 |
| Suicide Behavior | 0 | 0 |

**Abbreviations:** AUDIT-C, Alcohol Use Disorders Identification Test-Consumption; BH, Benjamini-Hochberg; C-SSRS, Columbia-Suicide Severity Rating Scale; ESS, Epworth Sleepiness Scale; F2, Follow-up Visit 2; PHQ-9, Patient Health Questionnaire-9; PSQI, Pittsburgh Sleep Quality Index; SD, standard deviation.

**Note:** For ESS, PSQI, and PHQ-9, change from Screening was analyzed using generalized estimating equations with an unstructured covariance matrix including Screening score, visit, treatment group, military status, age, and gender, with no imputation for missing data. AUDIT-C was analyzed using linear regression including Screening score, treatment group, military status, age, and gender, with no imputation for missing data. Treatment P values and Benjamini-Hochberg critical values are shown in the prespecified multiplicity order. One of the 5 continuous clinical outcomes met its corresponding BH criterion (CAPS-5). C-SSRS results were summarized descriptively and were not included in the multiplicity-controlled hypothesis testing. The CAPS-5 result shown here is the prespecified longitudinal analysis used in the multiplicity procedure; the subsequent baseline-adjusted multiple-imputation analysis corresponding to the primary PCL-5 model is reported in the main manuscript.

**PSQI:** PSQI data were available only for the early study cohort; Screening data were available for 20 Sham and 21 Active participants.

#### eTable 5. Participant Blinding Assessment During the Blinded Treatment Phase

| Visit and Measure | Active MeRT Arm (N = 77) | Sham MeRT Arm (N = 81) | Trial-Wide Estimate | 95% CI Limit | Interpretation |
| --- | --- | --- | --- | --- | --- |
| **Follow-up Visit 1 Assignment Guess** | | | | | |
| Guessed Active MeRT, No. (%) | 24 (31.2) | 18 (22.2) | NA | NA | NA |
| Guessed Sham MeRT, No. (%) | 9 (11.7) | 7 (8.6) | NA | NA | NA |
| Did not know, No. (%) | 35 (45.5) | 45 (55.6) | NA | NA | NA |
| Missing/no response, No. (%) | 9 (11.7) | 11 (13.6) | NA | NA | NA |

| Visit and Measure | Active MeRT Arm<br>(N = 77) | Sham MeRT Arm<br>(N = 81) | Trial-Wide Estimate | 95% CI Limit | Interpretation |
| --- | --- | --- | --- | --- | --- |
| Chi-square test | NA | NA | P = .6756 | NA | Response distribution did not differ significantly by arm |
| **Follow-up Visit 1 Blinding Indices** | | | | | |
| Bang Blinding Index | 0.2206 | -0.1571 | NA | Active lower limit, 0.0888;<br>Sham upper limit, -0.0440 | Modest excess Active identification; opposite-direction guessing in Sham |
| James Blinding Index | NA | NA | 0.79 | 95% CI, 0.72 to 0.86 | Substantial overall participant uncertainty |
| **Follow-up Visit 2 Assignment Guess** | | | | | |
| Guessed Active MeRT, No. (%) | 31 (40.3) | 23 (28.4) | NA | NA | NA |
| Guessed Sham MeRT, No. (%) | 12 (15.6) | 19 (23.5) | NA | NA | NA |
| Did not know, No. (%) | 23 (29.9) | 26 (32.1) | NA | NA | NA |
| Missing/no response, No. (%) | 11 (14.3) | 13 (16.0) | NA | NA | NA |
| Chi-square test | NA | NA | P = .5712 | NA | Response distribution did not differ significantly by arm |
| **Follow-up Visit 2 Blinding Indices** | | | | | |
| Bang Blinding Index | 0.2879 | -0.0588 | NA | Active lower limit, 0.1352;<br>Sham upper limit, 0.0980 | Modest excess Active identification; no directional evidence in Sham |
| James Blinding Index | NA | NA | 0.63 | 95% CI, 0.55 to 0.71 | Substantial uncertainty, reduced relative to Follow-up Visit 1 |

Bang Blinding Index values are arm specific and range from -1 to 1. Directional one-sided 95% limits are reported: a lower limit for the Active arm and an upper limit for the Sham arm. James Blinding Index values are trial wide and are reported with two-sided 95% confidence intervals.

Raw assignment-guess percentages use the randomized treatment-group denominators. Missing/no-response counts were calculated as the randomized group total minus the reported Active, Sham, and Do Not Know responses.

#### eFigure 1. Exploratory EEG Alpha Power, Posterior Coherence, and Clinical Change

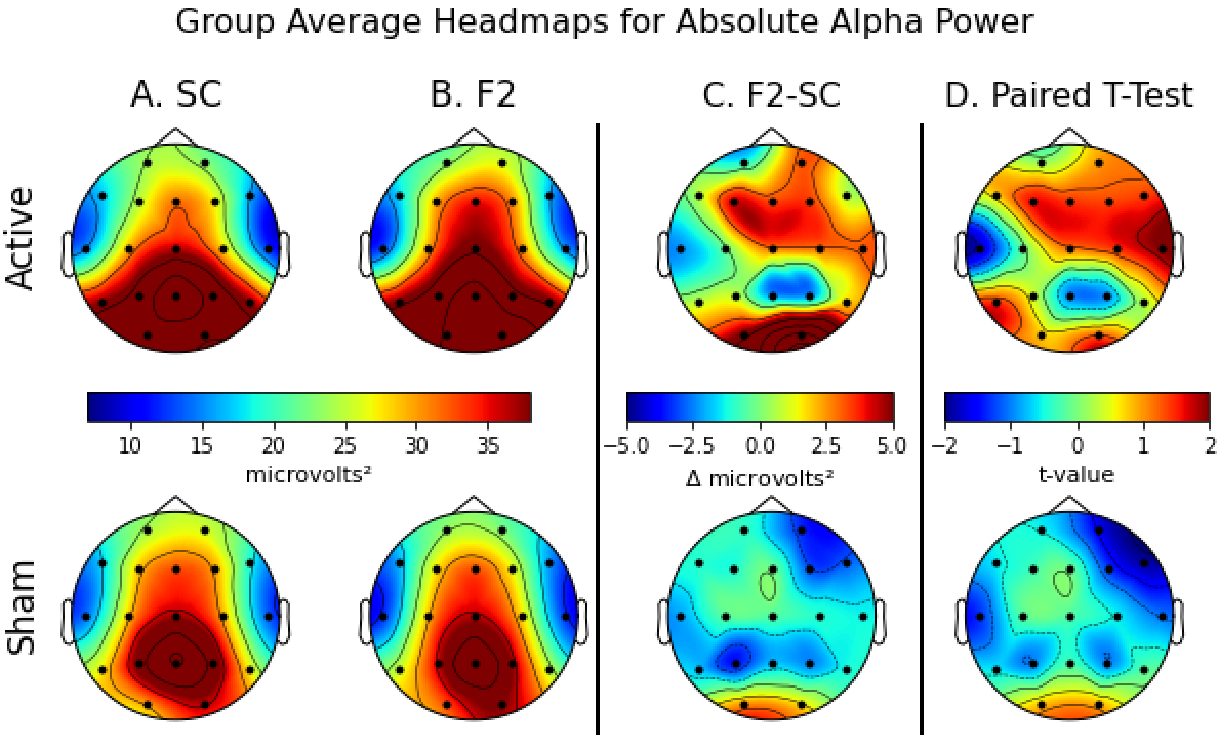


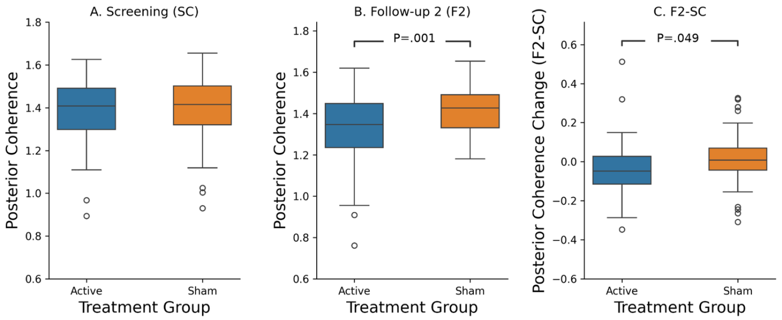


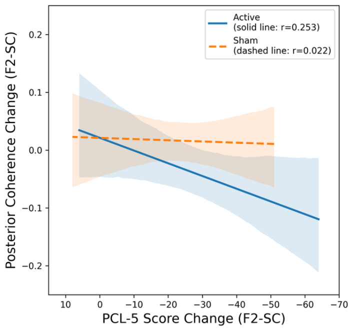


**Panel A.** Topographic group-average head maps of raw absolute power in the alpha band (8-13 Hz), with black dots representing electrode placement according to the International 10/20 EEG system. Head maps are shown from above, with the nose at the top and the left hemisphere on the reader's left. Active participants (n=57) are shown in the top row and Sham participants (n=66) in the bottom row. Columns show Screening (SC), Follow-up 2 (F2), the F2-SC difference in absolute alpha power ($\mu V^2$), and the t value from the within-group paired t test at each scalp location, respectively.

**Panel B.** Boxplots show multivariate posterior alpha coherence at Screening, F2, and pairwise change (F2-SC). Between-group Active-vs-Sham comparisons used 2-sided t tests. There was no between-group difference at Screening (n=50 Active, n=62 Sham; P=.561), whereas between-group differences were present at F2 (n=54 Active, n=61 Sham; P=.001) and for pairwise change (n=47 Active, n=58 Sham; P=.049).

**Panel C.** Correlation between change in posterior alpha coherence and change in PCL-5 score from Screening to F2. Changes were calculated as F2 minus Screening (F2-SC). Solid and dashed regression lines represent Active and Sham, respectively; shaded areas show 95% confidence intervals for the mean regression lines. Pearson correlation was r=.253 for Active (n=47; 95% CI, -0.04 to 0.50; P=.09) and r=.022 for Sham (n=58; 95% CI, -0.24 to 0.28; P=.87).

**Abbreviations:** F2, Follow-up Visit 2; PCL-5, PTSD Checklist for DSM-5; SC, Screening.

#### eFigure 2. Observed PCL-5 Scores Through Long-Term Follow-up Among Participants Randomized to Active Treatment

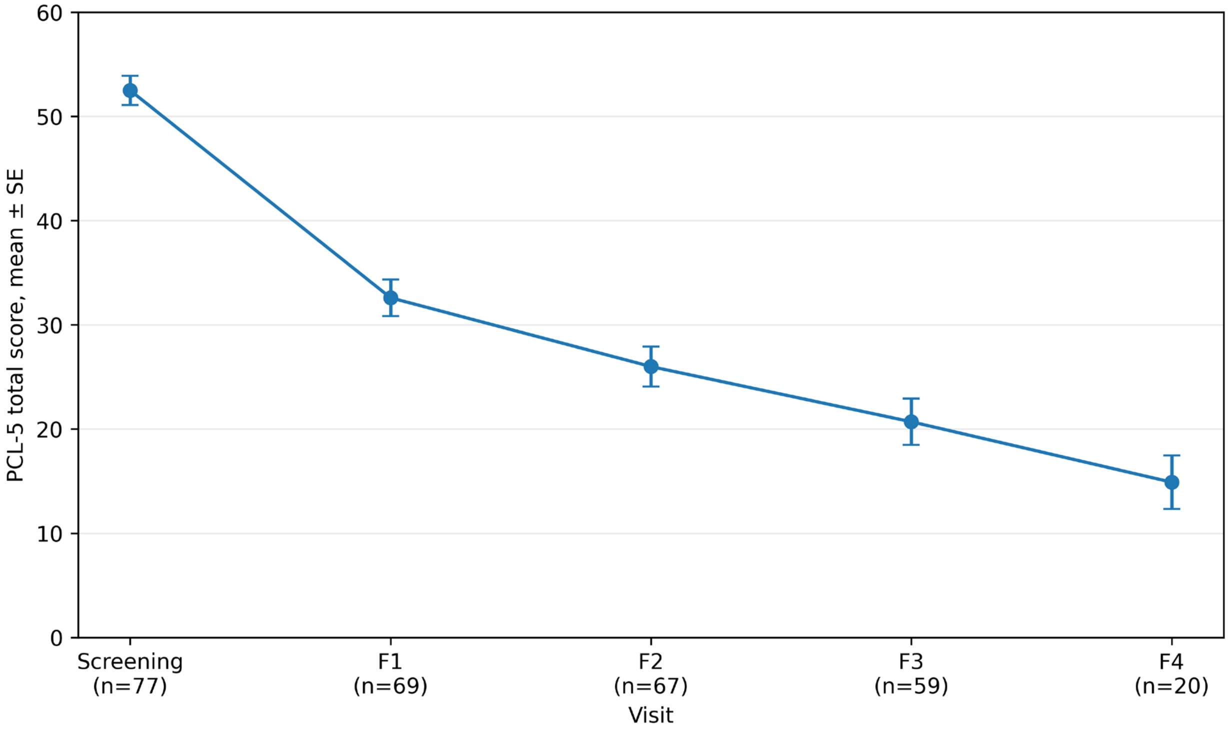


**Figure.** Observed mean PCL-5 total scores ± SE among participants originally assigned to Active treatment. Numbers observed were 77 at Screening, 69 at F1, 67 at F2, 59 at F3, and 20 at F4. An amendment removed the F4 follow-up mid-trial, thus the reduced cohort at F4 is not entirely attributable to attrition.

**Interpretation.** F3 and F4 are approximately 3 and 6 months after treatment initiation, respectively; an inverse-variance weighted regression across F2, F3, and F4 is consistent with continued symptom reduction after F2. Using mean PCL-5 scores at F2, F3, and F4 and expected visit dates of 38, 90, and 180 days after treatment onset, respectively, the weighted regression yielded a slope of −0.077 points per day (−2.34 points per month). The estimated additional changes in PCL-5 score from F2 were -4.04 at F3 and -10.93 at F4.

**Abbreviations:** F1, Follow-up Visit 1; F2, Follow-up Visit 2; F3, Follow-up Visit 3; F4, Follow-up Visit 4; PCL-5, PTSD Checklist for DSM-5; SE, standard error.

#### eReferences


1. Bang H, Ni L, Davis CE. Assessment of blinding in clinical trials. *Control Clin Trials*. 2004;25(2):143-156. doi:10.1016/j.cct.2003.10.016

2. Bang H, Flaherty SP, Kolahi J, Park J. Blinding assessment in clinical trials: A review of statistical methods and a proposal of blinding assessment protocol. *Clin Res Regul Aff*. 2010;27(2):42-51. doi:10.3109/10601331003777444

3. James KE, Bloch DA, Lee KK, Kraemer HC, Fuller RK. An Index for Assessing Blindness in a Multi-Centre Trial. *Stat Med*. 1996;15(13):1421-1434. doi:10.1002/(SICI)1097-0258(19960715)15:13<1421::AID-SIM266>3.0.CO;2-H

4. Blevins CA, Weathers FW, Davis MT, Witte TK, Domino JL. The Posttraumatic Stress Disorder Checklist for *DSM-5* (PCL-5): Development and Initial Psychometric Evaluation. *J Trauma Stress*. 2015;28(6):489-498. doi:10.1002/jts.22059

5. Weathers FW, Bovin MJ, Lee DJ, et al. The Clinician-Administered PTSD Scale for DSM–5 (CAPS-5): Development and initial psychometric evaluation in military veterans. *Psychol Assess*. 2018;30(3):383-395. doi:10.1037/pas0000486

6. Kroenke K, Spitzer RL, Williams JBW. The PHQ-9: Validity of a brief depression severity measure. *J Gen Intern Med*. 2001;16(9):606-613. doi:10.1046/j.1525-1497.2001.016009606.x

7. Johns MW. A New Method for Measuring Daytime Sleepiness: The Epworth Sleepiness Scale. *Sleep*. 1991;14(6):540-545. doi:10.1093/sleep/14.6.540

8. Buysse DJ, Reynolds CF, Monk TH, Berman SR, Kupfer DJ. The Pittsburgh sleep quality index: A new instrument for psychiatric practice and research. *Psychiatry Res*. 1989;28(2):193-213. doi:10.1016/0165-1781(89)90047-4

9. Bradley KA, McDonell MB, Bush K, Kivlahan DR, Diehr P, Fihn SD. The AUDIT alcohol consumption questions: reliability, validity, and responsiveness to change in older male primary care patients. *Alcohol Clin Exp Res*. 1998;22(8):1842-1849. doi:10.1111/j.1530-0277.1998.tb03991.x

10. Posner K, Brown GK, Stanley B, et al. The Columbia–Suicide Severity Rating Scale: Initial Validity and Internal Consistency Findings From Three Multisite Studies With Adolescents and Adults. *Am J Psychiatry*. 2011;168(12):1266-1277. doi:10.1176/appi.ajp.2011.10111704

11. Dupont WD, Plummer WD. PS power and sample size program available for free on the internet. *Control Clin Trials*. 1997;18(3):274. doi:10.1016/S0197-2456(97)00074-3

12. Dupont WD, Plummer WD. Power and sample size calculations for studies involving linear regression. *Control Clin Trials*. 1998;19(6):589-601. doi:10.1016/s0197-2456(98)00037-3

13. Little R, Rubin DB. *Statistical Analysis with Missing Data*. Wiley; 1987.

14. Tibshirani R. Regression shrinkage and selection via the lasso. *J R Stat Soc*. 1996;58:267-288.

15. Brand JPL. *Development, Implementation and Evaluation of Multiple Imputation Strategies for the Statistical Analysis of Incomplete Data Sets*. Erasmus University; 1999.

16. Lipkovich I, Ratitch B, O’Kelly M. Sensitivity to censored-at-random assumption in the analysis of time-to-event endpoints. *Pharm Stat*. 2016;15(3):216-229. doi:10.1002/pst.1738

17. Liang K, Zeger S. Longitudinal data analysis using generalized linear models. *Biometrika*. 1986;73(1):13-22.

18. Dmitrienko A, Tamhane AC, Wang X, Chen X. Stepwise Gatekeeping Procedures in Clinical Trial Applications. *Biom J*. 2006;48(6):984-991. doi:10.1002/bimj.200610274

19. Hochberg Y, Benjamini Y. More powerful procedures for multiple significance testing. *Stat Med*. 1990;9(7):811-818. doi:10.1002/sim.4780090710

20. Cohen J. *Statistical Power Analysis for the Behavioral Sciences*. 2nd ed. L. Erlbaum Associates; 1988.

21. Hunter JE, Schmidt FL. *Methods of Meta-Analysis: Correcting Error and Bias in Research Findings*. 2nd ed. Sage; 2004.

22. Franklin JC, Ribeiro JD, Fox KR, et al. Risk factors for suicidal thoughts and behaviors: A meta-analysis of 50 years of research. *Psychol Bull*. 2017;143(2):187-232. doi:10.1037/bul0000084

23. Gutner CA, Casement MD, Stavitsky Gilbert K, Resick PA. Change in sleep symptoms across Cognitive Processing Therapy and Prolonged Exposure: A longitudinal perspective. *Behav Res Ther*. 2013;51(12):817-822. doi:10.1016/j.brat.2013.09.008

24. Imperatori C, Farina B, Quintiliani MI, et al. Aberrant EEG functional connectivity and EEG power spectra in resting state post-traumatic stress disorder: A sLORETA study. *Biol Psychol*. 2014;102:10-17. doi:10.1016/j.biopsycho.2014.07.011

25. Clancy KJ, Andrzejewski JA, Simon J, Ding M, Schmidt NB, Li W. Posttraumatic Stress Disorder Is Associated with α Dysrhythmia across the Visual Cortex and the Default Mode Network. *eneuro*. 2020;7(4):ENEURO.0053-20.2020. doi:10.1523/ENEURO.0053-20.2020
